# Buried in the notes: a qualitative analysis of microvascular complication screening and clinical documentation gaps in diabetic care across Kisumu County, Kenya

**DOI:** 10.64898/2026.12.02.26369547

**Authors:** Herman Peter Owuor, Everlyne Oyar, Gladwel Kuya Sikoyo, Fredrick C. Otieno, George Ayodo

**Author notes:** Corresponding author (HPO).

## Abstract

Microvascular complications of type 2 diabetes require timely screening and reliable clinical documentation, yet the organization of these processes in public referral facilities remains poorly understood. This qualitative descriptive study explored barriers to screening and documentation across six public county hospitals in Kisumu County, Kenya. Purposive recruitment involved 37 healthcare managers and service providers, comprising 10 key informant and 27 in-depth interviews. Verbatim transcripts were analyzed using thematic framework analysis supported by NVivo 15. Participants described shortages of equipment for retinal and peripheral neuropathy assessment, intermittent laboratory reagent availability and predominantly symptom-driven screening and referral. They reported that complications were frequently recorded in unstructured clinical notes rather than dedicated electronic fields, and that power and connectivity failures prompted parallel paper and electronic workflows without consistent subsequent reconciliation. Poor coordination of referrals, staffing constraints, rotating personnel and limited in-service diabetes training further undermined continuity. Some facilities described useful safeguards, including mandatory digital fields, local quality improvement teams and internal record reviews. The findings suggest that improvements require both clinical resources and changes in documentation and organizational processes. Participants favored a simple structured complication-assessment checklist (proposed as the Diabetes Complication Assessment Tool [D-CAT]), incorporated into routine electronic records, with clearer referral feedback, periodic data reconciliation and targeted staff training. The study reflects provider accounts from six public county hospitals facilities and does not establish the prevalence of deficiencies across other settings.

## Introduction

The global epidemiological landscape is undergoing a profound and unprecedented shift, characterized by the rapid escalation of non-communicable diseases (NCDs) within low- and middle-income countries (LMICs) [1]. In sub-Saharan Africa, a region historically dominated by the demands of infectious diseases such as HIV/AIDS, tuberculosis, and malaria, Type 2 Diabetes Mellitus (T2DM) has emerged as a leading driver of premature mortality and long-term disability [2]. This dual burden of disease places severe strain on fragile public health infrastructures. The structural danger of diabetes does not lie solely in primary glycemic instability, but rather in its progressive, multi-systemic microvascular pathophysiologies. Over [3] time, poorly managed diabetes leads to accelerated microvascular damage, expressing clinically as diabetic retinopathy, nephropathy, and peripheral neuropathy [4]. These conditions represent the primary global causes of preventable blindness, end-stage renal disease requiring dialysis, and non-traumatic lower-limb amputations.

In low-resource clinical settings, preventing these life-altering long-term disabilities depends entirely on the implementation of proactive, continuous screening models at the primary and secondary hospital levels [5]. Clinical guidelines from organizations such as the International Diabetes Federation (IDF) and the World Health Organization (WHO) state that early microvascular screening must be run routinely [6]. Standard interventions-including annual visual acuity tests, monofilament foot exams, and baseline biochemistry screenings for microalbuminuria-are clinically proven to capture tissue degradation long before the presentation of advanced symptomatic damage (7, 8). Catching these indicators early allows clinical teams to deploy affordable, secondary preventative therapies, such as intensive blood pressure management, angiotensin-converting enzyme (ACE) inhibitors for renal protection, and targeted foot hygiene education [6–8]. This shift from reactive crisis management to proactive prevention saves lives and prevents catastrophic health expenditures for vulnerable families.

However, the public healthcare architecture in rural and peri-urban Kenya is severely constrained by an operational gap between high-level clinical guidelines and actual point-of-care capacity [10]. In public county hospitals, chronic care clinics face an unmanageable combination of structural roadblocks. These include severe deficits in diagnostic tools, chronic understaffing, and a lack of localized Standard Operating Procedures (SOPs) [11]. Furthermore, the recent transition toward digital data management systems has unintentionally worsened these tracking vulnerabilities [12]. Because digital tools were built by copying legacy paper registries that lacked a native, standalone chronic disease staging logic, modern health interfaces provide no dedicated data fields or tracking dashboards for microvascular complications [10–12]. Instead, clinicians are forced to record complex clinical information within unstructured free-text note fields, rendering longitudinal risk tracking practically impossible during rapid-fire public clinics [14].

While existing health services research in East Africa has focused heavily on the design and tracking efficiency of digital platforms for HIV/AIDS and tuberculosis, there remains a critical shortage of qualitative, empirical data exploring the actual operational and documentation barriers that disrupt microvascular screening in public NCD clinics. This study directly addresses this knowledge gap within the specific context of Western Kenya. The primary objective of this paper is to qualitatively explore the clinical barriers, diagnostic deficits, training shortages, and documentation workflows that affect microvascular complication screening across county hospitals in Kisumu County, Kenya. By examining these barriers through the direct, lived experiences of frontline healthcare workers, this paper provides a data-driven foundation for designing and deploying a targeted structured complication-assessment checklist—the Diabetes Complication Assessment Tool **(D-CAT)** capable of transforming public chronic disease management across the region.

## Materials and Methods

### Ethical considerations

The study was conducted in strict compliance with national and international bioethical guidelines for human subject research. Formal institutional regulatory approval was secured from the Masinde Muliro University of Science and Technology Institutional Scientific and Ethics Review Committee (Approval Protocol Number: MMUST/ISERC/194/2025), and a national research license was granted by the National Commission for Science, Technology and Innovation (License Number: NACOSTI/P/26/4183242). Additionally, administrative clearance was obtained from the Kisumu County Department of Health prior to field deployment. Every participant was fully apprised of the study’s scope, voluntary nature, and potential systemic benefits before signing a written informed consent form. To guarantee complete institutional and personal anonymity, all distinct facility names, specific geographic indicators, and identifiable administrative titles were stripped from the qualitative text blocks. All verbatims were assigned neutral, generic professional cadre labels during reporting to protect the respondents from institutional exposure.

### Study design

This ongoing study employs a qualitative descriptive design [13] coupled with a framework method approach [14] to investigate the direct, point-of-care realities, data-logging workflows, and structural barriers influencing chronic disease surveillance. Data collection commenced on March 10, 2026, and remains in progress. This design was selected because it allows for a comprehensive, low-inference description of practitioners’ experiences without forcing qualitative data into pre-existing quantitative models [13]. The study is grounded in a socio-technical systems framework [15], which evaluates clinical screening and documentation behaviors not as isolated professional choices, but as complex outcomes resulting from the intersection of facility organizational structures, physical resource availability, and digital data-logging interfaces.

### Study setting and institutional context

The study was conducted within the public healthcare network of Kisumu County, Kenya. Data collection spanned six public county hospitals: Kisumu County Referral Hospital (KCRH), Nyakach, Ahero, Kombewa, Muhoroni, and Chulaimbo county hospitals. All six participating facilities feature integrated Medical Outpatient Clinics (MOPC) mandated by the Kisumu County Department of Health to deliver long-term ambulatory care, medication dispensing, and laboratory monitoring for chronic non-communicable diseases, including Type 2 Diabetes Mellitus.

### Participant selection and sampling strategy

To secure a comprehensive, cross-functional understanding of the chronic care continuum, a purposive sampling strategy was used to recruit key institutional stakeholders across administrative, clinical, and auxiliary frontline levels. A total of 37 healthcare managers and service providers were recruited into the study. To meet the inclusion criteria, participants had to be actively deployed within the chronic care pipeline of one of the six participating facilities for a minimum of six consecutive months and routinely involved in requesting, processing, dispensing, or logging diabetes patient information.

The multidisciplinary cohort comprised Hospital Administrators (n = 6), Medical Superintendents (n = 4), MOPC Nurses or Nursing Directors (n = 6), Laboratory Managers (n = 6), Health Records Information Officers (HRIOs; n = 5), Pharmacy Managers (n = 5), Clinical Officers (n = 2), Physicians (n = 2), and a Medical Officer (n = 1), totaling 37 participants across the administrative and service delivery cadres.

### Data collection procedures and instrumentation

Primary qualitative data were collected via 37 individual qualitative interviews, comprising 10 Key Informant Interviews (KIIs; n = 10) with hospital administrative leadership (Hospital Administrators and Medical Superintendents) and 27 In-Depth Interviews (IDIs; n = 27) with frontline clinical and auxiliary service providers.

Data collection was executed at the respective health facilities by a team of five trained qualitative Research Assistants who had no prior clinical or personal relationships with the participants. All sessions were held in secluded, private facility rooms with minimal external interferences to protect participant confidentiality.

Interviews were guided by a semi-structured, pilot-tested interview instrument designed to probe specific clinical themes: point-of-care equipment availability, routine screening practices for retinopathy, nephropathy, and neuropathy, documentation habits within paper and digital interfaces (the Taifa Care EMR platform), inter-departmental communication channels, and localized professional training histories. All interview sessions lasted approximately 40 to 45 minutes and were audio-recorded with the explicit written permission of the respondents, backed up by concurrent field notes, and transcribed verbatim to yield a final corpus of 37 distinct transcripts.

### Data saturation and reflexivity

To ensure methodological and analytical rigor, theoretical and empirical data saturation was strictly embedded within the data collection cycle. Saturation was defined as the point of information redundancy where consecutive, iterative reviews of the primary transcripts and concurrent field notes by the coordination team yielded no novel institutional bottlenecks, no new clinical coding themes, and no further variations in described documentation behaviors. This point was achieved after completing the 32nd interview engagement; however, the remaining five scheduled multi-cadre interviews were fully executed and transcribed to confirm thematic stability across all six distinct county hospitals.

**Researcher reflexivity** was actively maintained throughout the conceptualization, fieldwork, and analytical phases to minimize confirmational and professional biases. The primary research team consisted of qualitative health systems researchers and independent data analysts who maintained no clinical deployment, administrative jurisdiction, or hierarchical reporting ties within the target public county hospitals. The five qualitative field assistants were native to the Western Kenya region, fluent in the local languages (English, Kiswahili, and Dholuo), and rigorously trained to position themselves as neutral academic observers.

To mitigate the power dynamics inherent in interviewing senior facility operators (such as Medical Superintendents and Hospital Administrators) and to minimize social desirability bias among frontline clinical officers and nurses, the interviewers explicitly framed the engagements as system-level, non-punitive mapping exercises. Field researchers maintained structured reflexivity journals immediately after each interview session, documenting personal cognitive reactions to systemic facility limitations (such as extreme understaffing and technical system drops). These self-critical records were cross-reviewed during weekly team meetings to ensure that the final framework matrix reflected the empirical text blocks of the participants rather than the preconceived clinical expectations of the investigative team.

### Data analysis and trustworthiness

Thematic framework analysis was executed and managed within the NVivo 15 (Lumivero) qualitative data analysis software environment. The analytical pipeline followed a rigorous five-stage framework method [14]:

a. **Familiarization:** Immersion in the raw audio and transcripts by the research team to note initial contextual themes, technical disruptions, and structural dynamics.
b. **Thematic framework development:** Constructing a structured, multi-tiered hierarchical codebook that balanced a priori screening barriers (derived from the study’s socio-technical framework [15]) with emerging, inductive structural factors, such as rotational staff churn and digital data loss.
c. **Indexing and coding:** Running an exhaustive coding process managed by an independent, experienced qualitative data analyst to minimize subjective coder bias and ensure analytical distance.
d. **Charting:** Extracting and clustering coded text blocks into unified thematic matrices organized by clinical department, cadre, and facility type.
e. **Mapping and interpretation:** Synthesizing the charted findings into data-infused qualitative prose to explain the underlying socio-technical relationships and resource barriers.

To establish qualitative trustworthiness and methodological rigor, several measures were systematically integrated. All qualitative research assistants underwent intensive, standardized training on the pilot-tested instruments. Verbatim transcripts were cross-checked against original audio logs by a senior researcher to verify linguistic and contextual accuracy. Data validity was protected through thick descriptive data, supported by the direct integration of dual or multiple participant verbatims per sub-theme to achieve robust triangulation.

## Results

### Facility profiles and respondent sociodemographic characteristics

The qualitative evaluation drew upon empirical data from 37 distinct interview engagements conducted across six public county hospitals within Kisumu County: Kisumu County Referral Hospital (KCRH), Nyakach, Ahero, Kombewa, Muhoroni, and Chulaimbo county hospitals.

Purposive sampling captured 37 healthcare managers and service providers spanning administrative leadership and frontline clinical actors to capture a cross-functional understanding of the chronic care ecosystem. Key Informant Interviews (KIIs; n = 10) targeted strategic facility management, comprising Hospital Administrators (n = 6) and Medical Superintendents (n = 4). In-Depth Interviews (IDIs; n = 27) captured operational workflows across frontline departments. This front line cohort included Medical Outpatient Clinic (MOPC) Nurses and Nursing Directors (n = 6), Laboratory Managers (n = 6), Health Records Information Officers (HRIOs; n = 5), Pharmacy Managers (n = 5), Clinical Officers (n = 2), Physicians (n = 2), and a Medical Officer (n = 1). The institutional and professional characteristics of the final study population are outlined in Table 1.

**Table 1.**
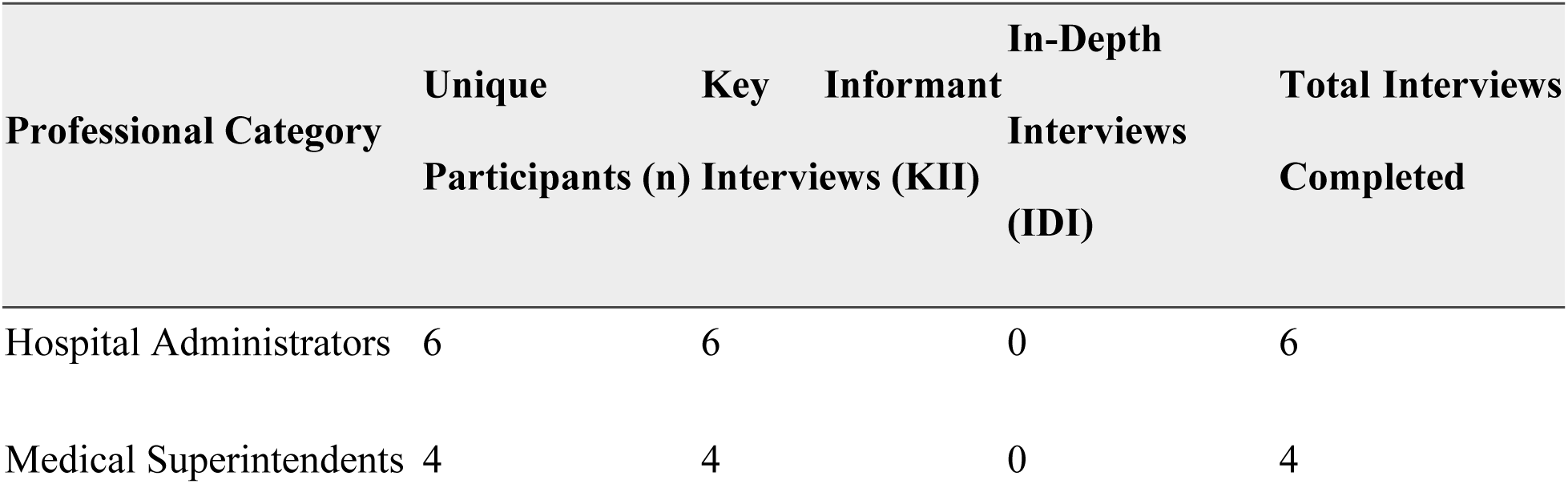
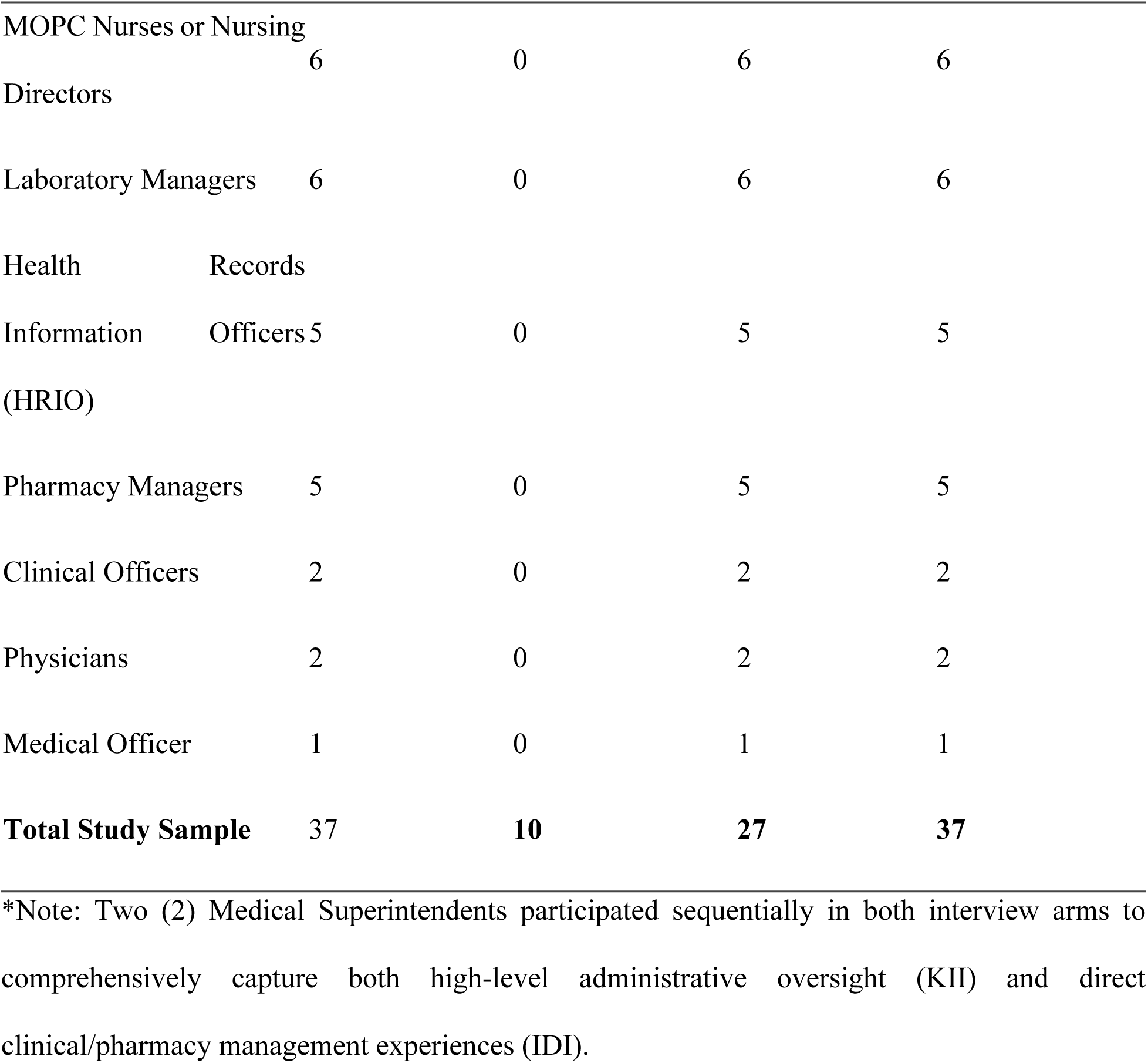
Professional Profiles and Interview Distribution of Study Participants.

| **Professional Category** | **Unique Participants (n)** | **Key Informant Interviews (KII)** | **In-Depth Interviews (IDI)** | **Total Interviews Completed** |
|---|---|---|---|---|
| Hospital Administrators | 6 | 6 | 0 | 6 |
| Medical Superintendents | 4 | 4 | 0 | 4 |
| MOPC Nurses or Nursing Directors | 6 | 0 | 6 | 6 |
| Laboratory Managers | 6 | 0 | 6 | 6 |
| Health Records Information Officers (HRIO) | 5 | 0 | 5 | 5 |
| Pharmacy Managers | 5 | 0 | 5 | 5 |
| Clinical Officers | 2 | 0 | 2 | 2 |
| Physicians | 2 | 0 | 2 | 2 |
| Medical Officer | 1 | 0 | 1 | 1 |
| **Total Study Sample** | 37 | **10** | **27** | **37** |

\*Note: Two (2) Medical Superintendents participated sequentially in both interview arms to comprehensively capture both high-level administrative oversight (KII) and direct clinical/pharmacy management experiences (IDI).

### Point-of-care equipment and laboratory reagent deficits

The primary thematic pattern emerging from the data highlights a clinical ecosystem where early, proactive surveillance for diabetic microvascular complications is severely constrained by a severe deficit of point-of-care equipment and a chronic shortage of fundamental laboratory reagents. This structural deficit substantially disrupts early screening pipelines across the target county hospitals.

### Ocular and neurological hardware shortages

Screening for diabetic retinopathy is virtually non-existent at the county hospital level. None of the evaluated facilities possessed functional fundus cameras, automated perimeters, or direct ophthalmoscopes within their outpatient chronic care departments. Frontline clinicians reported feeling professionally isolated, forced to assess advanced ocular damage using standard Snellen charts or simple penlight examinations, meaning microvascular retinal damage goes completely undetected:

> *“That is almost not done and this kind of clients are routinely referred. Any client that has any visual changes or visual issues are often referred for other assessments in Kisumu, so for our facility, unless we do have in-reaches, but they are not often maybe once a quarter. Most of the time they are referred out. As a facility, it’s not done routinely. Could be there’s a lack or a few resources, training.”* (Medical Superintendent, KII)
>
> *“The vital signs including random of [or] fasting in blood sugars are done before the patient comes to see the doctor, there’s no fundoscopy routinely done. Unless now the patient comes in with an eye issue then we send them for management to the ophthalmologist.”* (Physician, IDI) *“No, that’s the problem. We don’t have a fundoscopy. And that’s why I told you the eye screening here is a challenge. If there is a need for a fundoscopy based on a client’s needs, at least we request them to do a fundoscopy once in a year. So, we refer them outside the facility.”* (MOPC Clinical Officer, IDI)

Similarly, clinical tracking of peripheral diabetic neuropathy is undermined by a lack of basic physical assessment tools. Monofilaments (10g) and tuning forks are rarely available in daily MOPC consultation rooms, forcing clinicians to evaluate sensory degradation using unstandardized methods such as light finger touches or pinpricks.

### Chemistry reagent stockouts

The diagnostic pipeline for diabetic nephropathy suffers from frequent supply chain failures and broken clinical chemistry equipment. While the national protocol requires routine monitoring of renal function via microalbuminuria urine strips and serum biochemistry, automated chemistry analyzers frequently sit idle for months due to stockouts of reagents required for Urea, Electrolytes, and Creatinine (UEC) assays:

> *“Like we don’t have laboratory parameters. Like we cannot do UECs, urea creatinine levels in our labs. So, which is a core thing to follow up to this patient at least once in a year or when they present with complications suggesting of maybe kidney injuries, yes.”* (MOPC Clinical Officer, IDI)

Even when the machinery is functional, patients are often forced to pay out-of-pocket for these tests due to broader public health insurance processing delays. Because many patients cannot afford these out-of-pocket costs, routine baseline screening for early-stage chronic kidney disease is rarely completed.

### Reactive care patterns and uncoordinated referral pathways

Because proactive screening frameworks are broken, the care model across Kisumu County’s public county hospitals has shifted away from early prevention toward a strictly reactive crisis management approach.

#### Symptom-driven clinical triggers

Clinical interventions for microvascular complications are almost never initiated by a clinician’s proactive screening schedule. Instead, they are triggered by the patient voicing a severe, late-stage symptomatic complaint. Complications are typically documented only when they have progressed to an advanced, irreversible stage, such as sudden, profound vision loss, systemic edema, or an infected, non-healing foot ulcer:

> *“No. Unless a patient has a complaint, it is not captured.”* (MOPC Clinical Officer, IDI)

#### Closed-loop feedback failures

When advanced complications are identified, patients face complex and uncoordinated upward referral pathways. County hospitals lack a reliable, closed-loop referral system to transfer patients to higher-level specialty care at Jaramogi Oginga Odinga Teaching and Referral Hospital (JOOTRH).

Because there is no integrated, inter-hospital communication system or Health Information Exchange (HIE) mechanism, the referring hospital is left entirely blind to any subsequent clinical outcomes. The tracking system relies entirely on the patient’s ability to preserve, transport, and manually return a hardcopy back-referral note to their primary clinic:

> *“Not often, because the referring system is not well developed. So, there’s not very good communication between the referring facility and the receiving facility. So, you’d refer [prefer] a patient to KCRH, they would be reviewed. But being that they use a totally different system, and they may be unwilling to give the client written notes, this data would not appear here. They may go all the way… even get a surgery done. But if they’re digital and there’s no way to give that digital copy of the file, it will be a problem.”* (Medical Superintendent, KII)

Hospital administrators noted that a high percentage of referred patients simply default from care due to transportation costs, complex hospital bureaucracies, and lack of money for specialized treatments.

### Knowledge and practical application of diabetes documentation tools

Qualitative assessment of structural workflows revealed significant operational friction across the Taifa Care Electronic Medical Record (EMR) system—supplemented by traditional paper registers and patient files.

#### Infrastructure instability and hybrid workflow friction

Rather than facilitating digital efficiency, the current framework forces clinicians into disruptive, hybrid workflows where administrative and clinical staff simultaneously navigate both digital entries and physical records. This duplicate entry is driven by frequent power outages and severe network instability, which compromise the stability of the EMR software. When the digital platform fails, staff are forced to pivot to manual documentation, entering patient details into paper files and hard books to prevent total paralysis of the outpatient clinics:

> *“In this facility? So far, we don’t have any tool that I can say we have a tool for us to be able to do different things. So, we use the hard copy, so the internet connectivity is a problem. So, when it is not working, we go manual and we use files and then we record patients in the hard book.”* (MOPC Nurse, IDI)

#### Parallel records and missing data back-entry protocols

A major administrative failure occurs after these connectivity crises are resolved. In almost all sampled health facilities, there is no system or mandate for back-entering data from paper records into the Taifa Care system once power or network connectivity returns. This creates an incomplete digital record, fracturing data integrity and permanently burying acute clinical histories within physical paper stacks:

> *“Oh, they’re more or less the same. We have the same documentation system. Like here, we use both the registers and the Kenya EMR,Taifa Care. So, we do have patient files, we have the registers, and the Taifa Care.”* (HRIO, IDI)

Auxiliary departments, particularly diagnostic laboratories, operate within their own isolated paper-based systems. While clinical metrics are vital for monitoring microvascular progression, laboratory staff rely on standardized Ministry of Health (MOH) logbooks—such as the MOH 240 for raw laboratory results, the MOH 706 for monthly aggregate workload statistics, and the MOH 643 for commodity reporting—rather than integrated digital tracking:

> *“For the lab, we use MOH 240 to input patients the, the results, the lab results then monthly, the data that we generate is captured in the MOH 706… the facility has not come up with a good EMR… we have a floppy EMR which the network system is a problem so you know sometimes there are hybrid of manual versus EMR electronic data management and this one brings a lot of issues in data so data integrity is affected.”* (Laboratory Manager, IDI)

### Documentation gaps in sociodemographic and risk factor assessments

The thematic analysis revealed significant gaps in how patient sociodemographic data and chronic disease risk factors are systematically recorded. Across all six participating county hospitals, there are no standardized screening tools or dedicated Standard Operating Procedures (SOPs) for capturing the complete social profiles of diabetic patients.

#### Optional fields and data entry workarounds

While baseline sociodemographic data are routinely collected during a patient’s initial registration via the Taifa Care interface or physical admission charts at the general outpatient desk, the completeness of this information varies widely. Key fields like date of birth, telephone contacts, residential address, and physical height are frequently missing across different facilities.

The introduction of the Taifa Care EMR has created contradictory data-entry dynamics. Some health records managers noted that the system contains mandatory fields that theoretically prevent users from skipping sociodemographic lines at first registration. However, when fields are configured as optional within the digital template, staff bypass them to save time under heavy workloads:

> *“During the first registration, when a patient comes to the facility, that is where the social demographic data is being captured… with the Taifa care, you cannot leave out the social demographic data of a patient at any given point; you have to fill one to go to the next.”* (HRIO, IDI)

Laboratory and clinical managers strongly argued that leaving these fields as optional within the digital architecture directly causes the pervasive missing data found in patient files:

> *“For the EMR, I wish that, those sociodemographic… information are not made optional but they are made mandatory because… once you make them optional, then they’re the ones that, bring in this issue of let me skip resident. If residence is optional, then we see clearly there’s no need of asking her the telephone number… those things should be made mandatory.”* (Laboratory Manager, IDI)

#### Omission of lifestyle and familial metrics

These documentation gaps are even more pronounced regarding modifiable and non-modifiable chronic risk factors. Regular assessments of essential lifestyle drivers—such as physical activity levels, tobacco use, dietary habits, alcohol intake, and genetic family history—are rarely documented in standard care files. Clinicians openly acknowledged that they rarely gather or log these data, pointing to a severe shortage of frontline staff and high daily patient volumes in the outpatient clinics:

> *“It is tricky to say because we don’t have a particular tool that we use to capture all this information… It’s in between the notes. Yes. So, at times it will force you to use your eyes or read through for you to get.”* (MOPC Nurse, IDI)

Forced to manage heavy clinical workloads, staff prioritize short, transactional consultations that focus strictly on treating the active presenting complaint rather than conducting detailed history takes or reviewing long-term risk profiles:

> *“History taking has been a challenge because… of the numbers, you find that some clinicians are not able to go deep into getting the history of when the patient was diagnosed or for how long they have been on treatment. If they get a patient at their desk that is diabetic, they just manage the presenting complaint as per that result.”* (MOPC Clinical Officer, IDI)

While a separate wellness clinic structure exists in some facilities to capture lifestyle risk metrics, patient navigation between the primary MOPC and these wellness structures remains fragmented:

> *“Lifestyle, yes. But not so much routinely. I don’t think they usually capture the lifestyle. Though we have a wellness clinic where we refer these clients. At times these clients are captured from the awareness[wellness] clinic. And I think at awareness[wellness] clinic, they usually have a well-designated way of capturing risk factors to some of these chronic diseases.”* (MOPC Clinical Officer, IDI)
>
> *“I normally see them just on a note, no specific tools. That makes it very difficult sometimes to extract. But I think we need, if only we could get specific tools for documentation, I think it can be so good to us… So, I think we need some clear guidelines on what needs to be done so that we capture them in good time and we can easily get their information in an easier way.”* (MOPC Nurse, IDI)

Similarly, although diabetic patients are routinely referred for nutritional counseling regardless of their body mass index,the specific clinical outcomes of these specialized consultations are rarely recorded back in the primary medical charts:

> *“It is not well captured, but most of our diabetic patients are being referred for nutritional counseling regardless of whether they are malnourished or obese. We refer them for nutritional counseling on diet, but it is not recorded or well captured.”* (MOPC Clinical Officer, IDI)

### Physical examination protocols and procedural variations

The physical examination protocols for diabetic patients across the participating institutions are characterized by extreme procedural variations and a complete lack of standardized tracking tools. The thematic analysis revealed mixed feedback regarding the existence and operational utility of facility-level Standard Operating Procedures (SOPs) or diagnostic templates to guide physical evaluations.

#### Reliance on de-contextualized guidelines

While high-level clinical supervisors and medical officers noted that broad national guidelines—such as the Ministry of Health National Book for NCDs (Diabetes and Hypertension) and acute care protocols for Diabetic Ketoacidosis (DKA)—are theoretically available within the hospitals, frontline clinicians rarely utilize or refer to them during routine outpatient shifts. This heavy reliance on unstandardized pre-service college memories has created a sharp divide between basic vital sign tracking and specialized microvascular screening. All six facilities consistently capture baseline physiological metrics, including blood pressure, weight, body mass index (BMI), and temperature during triage. However, comprehensive, proactive microvascular examinations are almost entirely absent:

> *“Basically, we are using the, the national book for NCDs diabetes; that is what we use to guide us. Yes. There is a national guideline for diabetes and hypertension.”* (Medical Officer, IDI)
>
> *“We have forms for diabetes monitoring because in the ward, we monitor the sugar. That one is there. For management, we have the protocols from MOH that we use diabetes, the different kinds of presentation of diabetes – like DKA, there is a protocol for that. But these are protocols, not facility specific but MOH developed protocols.”* (Medical Superintendent, KII)
>
> *“We don’t have a standard template, just the general training from college that the clinicians have.”* (MOPC Clinical Officer, IDI)

#### Unstructured free-text reporting gaps

When physical findings are recorded, they are severely compromised by fragmented documentation practices. There is no structured template or dedicated section within the EMR, physical registers, or paper charts specifically designated for physical examinations. Findings are instead grouped into the general documentation space. Because these systems lack mandatory checkboxes or dedicated entry fields, the depth of reporting depends entirely on individual clinician preference, leading to extreme variations or complete omissions:

> *“There are no specific SOPs that we have printed and kept; we don’t have but we do have the lab works which we use and of course, the index of suspicion but there is no specific SOP that we have to follow up at least not by the hospital.”* (Physician, IDI) *“These ones, well, I would say it’s documented because there’s that part of examination, but being that it isn’t mandatory, some people skip it. Yes.”* (Medical Superintendent, KII)

Nursing and clinical records staff emphasized that vital diagnostic signs are buried deep within unstructured free-text progress notes, making longitudinal verification impossible:

> *“Um, a template trying to scan, but I think it is something that, uh, we were taught and probably that is what is still, that is what we have carried ourselves with, but I’ve never seen that template. Printed and put somewhere.”* (MOPC Nursing Director, IDI) *“From the notes that I have ever seen from our clinicians, I normally find them just in between the notes. Just in the notes. We don’t have a specific tool that you can just open and you must read.”* (MOPC Nurse, IDI)
>
> *“In the general examination, a clinician might write that a patient has lower limb swelling or edema. That is the only thing recorded.”* (MOPC Clinical Officer, IDI)

### Documentation gaps in microvascular diabetes complications

A critical administrative and clinical breakdown identified within the public healthcare network is the complete absence of dedicated electronic templates or data-entry forms within the primary EMR interface to capture or categorize long-term diabetic complications.

#### Diagnostic abbreviation practices

Consensus among outpatient clinical staff confirmed that the active software configurations only support the entry of generic, homogeneous diabetes indicators. Because the digital infrastructure lacks specialized sub-fields, clinicians routinely abbreviate all presentations under a single, unrefined category code (“DDM”), which systematically masks microvascular pathologies and leaves subsequent clinicians blind to historical clinical risks:

> *“What I always see, is just a diabetic, if it is a diagnosis of diabetes, you just see, it is diabetic. And they always abbreviate it as DDM.”* (HRIO, IDI)
>
> *“Well, the tool itself doesn’t have a place for indicating complications.”* (Physician, IDI)

This digital configuration deficit causes immediate omissions in daily health records tracking. Frontline health records professionals disclosed that advanced complications are completely dropped during digital data entry and paper logging, rendering the true disease burden invisible within institutional databases:

> *“So far, we’ve not had complications being recorded, so I think these are documentation issues at the clinical area. Patients with complications are not being recorded both in the registers and the Kenya EMR.”* (HRIO, IDI)

#### Conflicting core tool knowledge

The thematic analysis revealed a stark conflict in institutional knowledge between administrative records staff and frontline clinical providers regarding the availability and utilization of standard Ministry of Health (MOH) data collection tools. While Health Records and Information Officers (HRIOs) insisted that comprehensive hardcopy MOH registers and reporting forms exist to capture chronic complications, clinicians openly stated that these specific forms are either entirely absent from their clinics or non-existent in the active workflows.

Instead of utilizing specialized complication logs, facilities rely on generalized, high-level administrative workload indicators—such as the MOH 717 workload summary, the MOH 705A and B outpatient registers, and the newer MOH 740 chronic disease monitoring tool. Because these tools are structured around basic aggregate counts of new diabetes diagnoses, they fail to track the individual progress of microvascular disease:

> *“So they are being captured in 717, MOH717, that is the workload; MOH705A and B, that is under for DMs, new DMs are being recorded there; and…I think only those two, plus the 740 which is the new reporting tool.”* (HRIO, IDI)

#### Resource barriers and tertiary referrals

Because facilities lack basic point-of-care diagnostic tools—such as Electrocardiograms (ECGs) and automated laboratory analyzers for Glycated Hemoglobin (HbA1c) assays—hospitals cannot perform routine monitoring. This operational deficit forces clinicians to run an entirely reactive, symptom-driven care model. Rather than actively managing microvascular progression locally, county hospitals routinely refer asymptomatic chronic care patients to the tertiary apex facility, Jaramogi Oginga Odinga Teaching and Referral Hospital (JOOTRH), every six months for baseline comprehensive reviews:

> *“Yes, there is the guideline that our clinicians use to do this assessment. Again, being that we don’t have things like ECG, biochemistries to analyze things like Hb1c [HbA1c]. Most of these clients, every six months, have to be referred out. So, every six months, if there’s no symptom that comes up, they have to be referred out to JTRH [JOOTRH] for this comprehensive assessment. If something comes up before the six months, then they just have to go for the next clinic visit.”* (Medical Superintendent, KII)

### Patient management, auxiliary tracks, and inter-departmental coordination

#### Parallel infectious disease silos

The analysis of chronic disease workflows demonstrated a severe integration deficit regarding the concurrent management of infectious diseases—specifically Human Immunodeficiency Virus (HIV) and Tuberculosis (TB)—within the primary diabetic clinical spaces. Rather than operating as a centralized, multi-morbidity care model, public county hospitals manage these chronic conditions through strictly independent, parallel clinics.

While routine HIV screening and basic TB triage are mandated as universal requirements for all patients entering the hospital infrastructure at the initial outpatient department (OPD) triage gate, no specialized infectious disease interventions are integrated into the Medical Outpatient Clinic (MOPC) diabetes days. Diabetic patients routinely bypass routine TB screening because their scheduled visits are viewed purely as maintenance follow-ups rather than acute clinical presentations:

> *“So, I think mostly maybe, being that these clients usually just come for their special clinic, being that they have just come [crome] for their normal routine diabetic clinic. So, maybe they might skip because they are not sick clients; and that is why I have told you, these clients just go directly system that we have. So, they might skip the screening part of the TB because they have just come for review of their DM follow up so you might find that maybe they might skip the screening part of the entry into the facility to the normal OPD.”* (HRIO, IDI)

As a result of this parallel structure, there are no shared Standard Operating Procedures (SOPs) or clinical guidelines to help frontline clinicians manage diabetic patients who have concurrent HIV or TB infections. Responsibility falls entirely on the individual clinician to actively search through separate database interfaces or manual paper charts to check if a patient’s infectious disease profile has been documented by the Comprehensive Care Centre (CCC) or the TB clinic:

> *“Unless you forgetting all clients who come to the hospital, they have to start with the HIV testing, irrespective of their condition… [but] it is just running parallel; because we have got the CCC clinic running as an independent clinic in the facility and not as an OPD section… they have got their different system… and on this other end we are using the files, and the clinicians are also different. There are two different clinicians dealing with this particular client. So, I think the referral will not take place and the HIV client will just be seen in their files, in the system of the CCC, and not on this other end.”* (HRIO, IDI)

#### Nutritional clinic linkages

In contrast to the siloed approach for infectious diseases, live referrals and active nutritionist attendance are successfully integrated into the routine diabetes care days. All six participating county hospitals utilize dedicated nutritionists who work closely with outpatient clinical staff during diabetic clinics.

During baseline triage, essential metabolic indicators like body weight and Body Mass Index (BMI) are consistently logged in the primary charts. Diabetic patients are then systematically linked to the nutrition clinic for structured counseling regarding dietary modification, lifestyle adjustments, and metabolic self-care protocols-even though, as noted earlier, detailed counseling notes rarely flow back into the primary MOPC medical file:

> *“This is captured very well, we have a nutritionist on board and also when the patient comes in these are the first things to be screened for, weight, okay, which involves the obesity malnutrition, the BMI is done before the patient sees the doctor… whenever we are having the diabetic clinic day the nutritionists are always there with us.”* (Physician, IDI)
>
> *“Health education is given and most of these diabetic patients, almost all of these diabetic patients are usually linked to nutrition clinic because it is from the nutrition department that they are guided on their diet. Yes. Their do’s and they don’t.”* (MOPC Nurse, IDI)

#### Laboratory data pipelines

The structural pipeline for recording, storing, and transmitting diabetic laboratory results faces significant digital and infrastructural disruptions. There are no specialized SOPs or tracking logbooks dedicated specifically to testing and documenting specimens from patients with Type 2 Diabetes Mellitus; instead, auxiliary staff process these samples under generic protocols used for all diagnostic investigations.

While the Taifa Care EMR platform is designed to act as the primary channel for ordering tests and returning diagnostic metrics from the laboratory to the clinician’s desk, its practical utility is undermined by a lack of communication features. The interface populates incoming laboratory workflows as isolated, transactional requests without signaling the patient’s underlying chronic disease profile. To identify a patient as diabetic or screen for emerging organ damage, laboratory technicians must proactively open separate background windows and navigate deep into the longitudinal history. Because of heavy daily patient volumes in public labs, staff lack the time to review these background files, creating an institutional barrier between the diagnostic and clinical teams:

> *“The ones which are requested online we send [to] them online we enter into the system and send to them to the clinician or the ones which are sent manually we just print the printout and attach to the… and give the patient the printout.”* (Laboratory Manager, IDI)
>
> *“Yeah. So, the results usually get documented in the lab register at the lab, after the results, receiving the request and feeding in the results after the tests are done; and also, a copy is also being made and being attached to the files mostly when the results have a copy to be attached, or the lab request form being filled with the results, they are being attached to that particular file. Yeah.”* (HRIO, IDI)
>
> *“Yeah. At times, there are gaps. Yes. Some are not all that. All the results are not keyed in the system. At times, you will find by the time the results were out, there was a drop-down of the system. So, the system would not have all the results.”* (HRIO, IDI)

#### Pharmacy dispensing and intra-system communication gaps

The management and documentation of diabetic medications at the pharmacy level mirror the unrefined, transactional workflows observed in the diagnostic departments. Patients presenting with chronic non-communicable conditions are treated identically to the general outpatient population, queuing at uniform dispensing hatches without specialized medication counseling pathways or distinct clinical tracking metrics.

While the Taifa Care platform supports digital prescriptions and electronic signature logging, the software architecture isolates the dispensing screen to show only active drug names and dosages. This configuration forces pharmacy managers to independently search through medical histories if they need to check for complications, evaluate contraindications, or assess historical treatment adherence:

> *“They are dispensed and documented the same way other medications are recorded… Mark you, do you know the prescriptions are signed through the system. They are not manual prescriptions.”* (Hospital Administrator, KII)
>
> *“Unless you check now that the patient is to revert, now that one will be upon the one dispensing to check. Otherwise, whatever, when you open the pharmacy part, whatever is displayed to you first is what has been prescribed. So, if you think there is something you need to look more about the patient, it’s usually your initiative to click on the patient and history.”* (Pharmacy Manager, IDI)

These tracking challenges are worsened by frequent public supply chain deficits, forcing staff to print physical prescriptions so patients can buy their medications out-of-pocket at private pharmacies. Finally, because the EMR platform lacks built-in messaging features between departments, pharmacists cannot communicate digitally with prescribing clinicians to clarify dosages or flag potential drug-drug interactions. Instead, staff must rely on personal phone calls or verbal messages carried by the patient, highlighting a communication gap that pharmacy managers described as an unrecorded “bubble”:

> *“For now, we just make a call. Ah, ah. Yeah. There is no provision for… Well, there is no provision for communicating to the doctor through the system. So, you basically… There is no… You don’t keep a record of that. So, it’s a bubble communication. Bubble communication.”* (Pharmacy Manager, IDI)

### Data synchronization vulnerabilities and institutional reporting deficits

The transition toward digital records storage under the Taifa Care EMR framework has created dual-system workflow friction across all facilities. While EMR portals offer interactive mandatory fields that provide clinical standardization when online, frequent electrical power spikes and network drops frequently compromise data entry.

#### The legacy register problem

A core structural vulnerability identified within the digital health infrastructure is the fundamental design strategy of the government-mandated Taifa Care platform. Rather than building a modern, comprehensive data structure for non-communicable diseases, developers built the system by directly digitizing old, pre-existing physical Ministry of Health (MOH) registers. Because public chronic care guidelines historically lacked a dedicated, standalone paper register for Type 2 Diabetes Mellitus, the active EMR configurations launched without a specialized diabetes module or secondary sub-coding blocks. This legacy gap means that health records officers cannot generate or export diabetes-specific data sets, as the underlying register format was never developed or programmed into the platform:

> *“The challenge with diabetes is, the way Taifa Care was developed, and they just used the register, the MOH [MH] registers that were there before. So, diabetes did not have a register. So, if you were to download those reports, you would not find that register. It had not been developed.”* (HRIO, IDI)

This digital gap has caused massive procedural disparities between facilities. While some hospitals have completely abandoned traditional tracking tools to rely solely on the unstable EMR system, others run dual-track workflows that combine manual tallies, paper files, and digital registries. This lack of standardization complicates data collection and compromises the integrity of the data:

> *“We use all of them: the MOH workload register, MOH summary tool, monthly reports, and KHIS.”* (HRIO, IDI)
>
> *“We only use HMIS. We don’t use registers. We don’t use files anymore.”* (Hospital Administrator, KII)

#### Manual reconciliations and data synchronization gaps

When network disruptions occur, staff switch to unstandardized paper records, handwritten progress sheets, and manual registers. Because physical paper records lack structured, binary checklist fields for microvascular complications, clinical notes vary drastically based on individual clinician habits. This hybrid data collection process creates severe synchronization challenges at the end of each reporting month. Medical records personnel are forced to manually reconcile incomplete digital logs against extensive paper stacks. Under heavy clinical workloads, some diagnostic metrics are released directly to the patient without being documented in any central logbook, leading to data loss and unreliability:

> *“We use both the registers and the Kenya EMR, that is also the Taifa care… the system is low you go back to the manual yeah so now at the end when you want to collect data it’s very confusing so you don’t know which ones were put in the system… some staffs due to high workload and pressure work they maybe release the results without recording the results that can be impossible to follow.”* HRIO, IDI)
>
> *“The shortcoming of hard copies, it is not standardized… when I’m doing the taking history and physical examination of the patient, it is based on person to person. But when it comes to the system, there are those key things you must key in. So, it is standardized.”* (MOPC Nursing Director, IDI)

#### KHIS disconnect and dashboard limitations

This documentation gap is particularly severe regarding diabetes foot complications and advanced structural tissue decay. While manual logbooks formerly included summary notes for severe events, the current digital dashboards drop these tracking features entirely. Important clinical changes—such as peripheral nerve degeneration, arterial blockages, and lower-limb amputations—remain hidden within unstructured text blocks, making it impossible to analyze localized trends or track patient progress:

> *“In the old manual files, it used to be available. In the digital system, the system does not summarize this. So it could be, yes, it’s captured somewhere within those clinical encounter forms. But that dashboard that we pick out… does not really highlight these issues… we can see that this patient had this foot amputated, and maybe this organ is damaged. These ones need to be captured.”* (Medical Superintendent, KII)

This digital disconnect is further worsened by a complete lack of integration between the Taifa Care EMR and the Kenya Health Information System (KHIS). Because the two systems operate independently, health records personnel must manually pull numbers from the EMR and upload them to the national database. During this manual transfer, critical diabetic indicators are frequently lost or omitted because the local software fails to capture the detailed fields required by the KHIS:

> *“That system is not integrated with KHIS it works independently, we pull data from it is when we upload it to KHIS… [When we] narrow down to diabetic indicators… some are missing, some are missing.”* (HRIO, IDI)
>
> *“Then data management, we usually do reports. After doing reports, we start with the source document. This is the register. From register, you go to tally sheet. From tally sheet, we go to the reporting tools. The ones we have. Then from there, we put them to KHIS.”* (HRIO, IDI)
>
> *“Initially, we used to use the black books before the registers were developed to capture the hypertension and diabetes patients. So, for now, we have got the registers, that is the 240 [outpatient/chronic disease] registers that are being documented. We have got the inpatient files that we have also procured. And we have also noticed that there is a reporting tool in the KHIS that has been there, purely for the HTN, MOH740. But previously we used to just record in 717 and 705B.”* (HRIO, IDI)

#### Fragmented oversight and data quality feedback loops

The qualitative data revealed a near-total failure in communication feedback loops regarding data quality between local facilities and county administrative bodies—specifically the Sub-County Health Management Teams (SCHMT) and County Health Management Teams (CHMT). The vast majority of frontline healthcare providers and clinical decision-makers stated that they never receive analytical reports, data quality audits, or performance feedback from county oversight teams.

The rare data corrections that do occur are restricted entirely to the medical records office, where health records officers are occasionally instructed to fix mathematical errors in monthly tallies before resubmitting. This administrative barrier keeps clinical staff completely isolated from the data processing cycle. Because clinicians never see these data quality reviews, identical documentation mistakes repeat indefinitely across outpatient departments, preventing any systemic improvements in chronic care records:

> *“I will be honest; the data probably doesn’t reach the clinicians as such. Probably just the records team, and probably they receive, but as the clinicians on the ground rarely receive these reports. Actually, almost never.”* (Physician, IDI)
>
> *“Currently, maybe that one can be answered well by the records officer. I would say, personally, I’ve not had any report concerning the feedback from the sub-county or from the county.”* (MOPC Nurse, IDI)

### Structural resource barriers: staffing shortages, EMR downtime, and training droughts

#### Workload pressure and documentation omissions

The primary barrier to complete and accurate clinical documentation is a severe structural shortage of human resources across all evaluated public county hospitals. Every respondent identified severe understaffing as the main driver of poor medical recording, data omissions, and compromised patient safety. Frontline practitioners handle an intense daily workload of 30 to 35 complex patients per shift. This overwhelming patient volume forces clinicians to rush through consultations to prevent total clinic gridlock.

As the clinic progresses and staff face cognitive and physical fatigue, the depth of clinical evaluations drops sharply. To save time and manage long queues of increasingly frustrated patients, clinicians shorten their consultations, focus only on the immediate presenting complaint, and drop comprehensive microvascular screenings and detailed data logging entirely:

> *“The workload is high because the patient number one and number seventy will not get the same treatment. Number one you might get the full, number seventy you are tired so errors can come in… and that time you want to get done with the clinic, also the patient is rowdy… because remember diabetic is hungry waiting… those are the challenges we get especially in terms of staffing.”* (Physician, IDI)

Hospital administrators emphasized that this staffing shortage undermines the core clinical structures required for safe chronic disease management. County hospitals are mandated by national guidelines to have specialized physicians on staff to monitor organ damage and manage complex non-communicable diseases. In practice, however, these specialist roles remain empty. Medical superintendents noted that medical officer posts are understaffed by up to 80%, while clinical officer cadres face a 60% to 70% shortage.To cope with these deficits, hospitals rely heavily on rotating interns and temporary staff without structured clinic onboarding, further disrupting documentation continuity. Respondents directly linked these gaps to a violation of the constitutional right to the highest attainable standard of health care:

> *“The second barrier is, of course, the human resource. For quality of care, you really have to have two main things. Sometimes people call them three, but the two main ones are the structures and the processes. So, my second barrier is about the structure*.
>
> *The structure here, we’re talking about the human resource. It’s inadequate, so fairly inadequate. For example, a level four facility needs to have a physician. This is a facility which does not have a physician. It needs to have a number of medical officers, almost understaffed by 80 percent. A number of clinical officers understaffed by 60 or 70 percent. It is a serious problem with quality… if you were to look at it at the lens of the patient, they’re receiving substandard care. And it’s against the constitution, which clearly indicates that people should have the highest level of care that’s available in the country… The third gap is on the processes.”* (Medical Superintendent, KII)
>
> *“I think staff attitude and the shortage of staff are the main barriers. I think those are the main barriers preventing us to meet the requirements.”* (MOPC Clinical Officer, IDI)

#### Infrastructure instability and EMR platform gaps

The technical implementation of the Taifa Care EMR platform is severely hindered by technical instability and poor connectivity. Clinicians across multiple facilities reported that the system frequently crashes or drops offline. Even when facilities utilize satellite internet systems (such as Starlink), local power outages create an immediate backlog of un-uploaded clinical data. These chronic network issues and software instability directly cause data loss, discouraging providers from using the system and forcing them to abandon the digital platform entirely during high-volume outpatient shifts:

> *“If I’ll be honest, the system itself, I’m not particularly, I’m not using it as such because of the challenges that I face whenever I use it. Yeah, in terms of network downtime. So, I find myself sometimes just even not using it at all.”* (Physician, KII)
>
> *“One workload. Then the EMR itself. Because there’s a lot of data that is being lost. And probably training.”* (Physician, KII)
>
> *“Of course, there are those serious gaps, structural gaps, for example, the inadequacy of the human resource and system downtimes. If you are seeing clients and then we are using sterling, which is sterile satellite based, but if power goes off, the backlog of uploading all this into the system always brings serious issues. Again, you are only one clinical officer of two, handling the whole facility.”* (Medical Superintendent, KII) *“The challenge that we have is that we are trying to move towards digitization, and the software that we have been given to use by the government is a challenging software. It keeps falling on and off, and it keeps, it is a software that is not stable, today is it working, tomorrow it is not working. So, we lose a lot of reports. I can say data gets lost there.”* (Medical Superintendent, KII)

#### Institutional training drought and pre-service reliance

The final major barrier to complete and accurate chronic care management is a profound institutional training drought. The vast majority of frontline medical personnel revealed that they have never received formal in-service training or refresher courses regarding modern diabetes guidelines, insulin titration protocols, or neurovascular assessment techniques. Instead, clinicians survive entirely on old pre-service college memory to guide their daily clinical decisions.

Medical superintendents openly admitted that the entire sub-county chronic care delivery network survives on basic pre-service knowledge, as the health sector offers minimal structural support for post-qualification diabetes education. This lack of continuous medical education (CME) leaves staff poorly equipped to recognize or document early microvascular decay, locking the healthcare workforce into outdated patterns of reactive care:

> *“I think on training, the pre-service has done a lot of work, because most of the officers are really surviving on the pre-training services. There is not much that we as a system, as a healthcare sector, do to train our officers to be able to take care of diabetes.”* (Medical Superintendent, KII)
>
> *“The only training I had is the one from school, but from there I have not had any extra training.”* (Medical Superintendent, KII)

This training drought is worsened by severe professional isolation across auxiliary cadres. While some clinical officers who specialize in non-communicable diseases (NCDs) utilize their personal advanced qualifications, laboratory and pharmaceutical managers are completely cut off from the educational cycle. Multiple department heads reported working for years without a single day of in-service diabetic updates:

> *“Last time I trained, I can’t even remember… Since I reported here, we have never been trained about diabetes, the trainings should start in clinic, you have nothing, you know.”* (Laboratory Manager, IDI)
>
> *“That’s one I’ve never heard, I’ve never heard the diabetic training, maybe if it was done for clinician clinical team but laboratory team not.”* (Laboratory Manager, IDI)

#### Rotational staff churn and knowledge gaps

The technical capacity of frontline teams is further disrupted by continuous staff rotations and the uncoordinated deployment of new monitoring tools. Medical officers, clinical interns, and nursing staff rotate through the MOPCs as their terms finish, preventing any institutional continuity. These rotating teams rarely receive structural pre-service orientation regarding specific clinic workflows, relying instead on hands-on, limited in-service guidance:

> *“So, the consultants are fixed but the medical officer, the clinicians, the interns, they change as their rotation finishes, so most of them don’t have a pre training they get in service training which is limited I would say it’s a complete training, its hands on.”* (Physician, KII)

This high staff turnover creates a permanent knowledge gap where individual clinicians interpret patient metrics using unstandardized, person-to-person criteria. Health records managers noted that even when the county distributes new monitoring tools and updated registers, they are deployed without any accompanying orientation or user training:

> *“First, you see, we should have continuous on-job, on-job training for documentation of these NCDs because the person who is seeing, documenting today won’t be the same person tomorrow… some of them might not know how to document it very well, which also we should accept.”* (Health Records Manager, IDI)
>
> *“Yeah, that one may affect maybe because you find that even the new tools that were disbursed in the facility, there was no training that was done. The registers just came and we start documenting. So, maybe that training is needed there.”* (Health Records Manager, IDI)

Frontline providers emphasized that this knowledge gap acts as a more severe barrier than basic staffing shortages. They argued that multiplying the number of untrained clinicians would still fail to fix the pervasiveness of missing records if the staff do not know what indicators are expected of us:

> *“I think a serious barrier, I would say, is the knowledge gap. Not everyone has full information of what is required of him or her. Before I even go to the staff shortage. Because we might be many, yet we are not doing the right things. Simply because we don’t know what we are supposed to be doing. So, I think the first thing is for us to know whatever is expected of us, even before we ask for numbers. Because we might go ahead saying that we are few, we are few. Okay, when you are given just one person or two patients, now handle this. And still, you might realize that you may still have gaps. Even in handling the two, only the two that you are given. So, I think the first and the most important thing for us is to have that knowledge. Yes.”* (MOPC Nurse, IDI)

#### In-service training droughts and stationery stockouts

Frontline providers also reported a near-total absence of structured, facility-level in-service training on diabetic microvascular screening and updated clinical protocols, leaving clinicians dependent on occasional external conferences or pre-service college training:

> *“Yeah, I actually, yes, I remember I attended, there is a conference on, it is called KDFGO [Kenya Diabetes Study Group / KDSG], I don’t know if you know it, for diabetes, for the whole country, it is Kenya diabetes something…I did a training but basically it is just a general conference. But at the hospital level, not yet. Yes.”* (Medical Officer, IDI)

The operational challenges facing sub-county chronic care departments are worsened by severe point-of-care resource limitations and supply chain failures. When network connections drop, facilities become entirely dependent on traditional stationery. However, essential paper supplies—including patient files, intake sheets, chart papers, and printing toners—routinely go out of stock toward the end of each fiscal budget quarter. During these stockouts, tracking and protecting chronic medical histories becomes nearly impossible, leading directly to missing patient charts and data fragmentation:

> *“With the manual system, you always have to purchase files, papers, and toners. Sometimes these go out of stock towards the end of a budget quarter. Maintaining files for MOPC patients becomes a challenge during those times, and files can get lost.”* (Pharmacy Manager, IDI)

### Local structural enablers for data quality and completeness

Despite these severe structural barriers, the qualitative analysis identified specific digital and local administrative mechanisms that act as enablers for good clinical documentation and data quality.

### Mandatory input validation gates

Within the digital workspace, clinicians noted that the Taifa Care EMR platform provides helpful structure through mandatory data-entry blocks and interactive reminders. When configured correctly, these input validations act as a strict safeguard that prevents users from skipping lines or submitting incomplete records. This digital control is highly effective for nutritional tracking, where the software locks the clinical entry panel until basic metrics like height, weight, and BMI are filled:

> *“That’s why we are going digital, because with digital, we have reminders from the system. If you key in some things and you forget to fill in, then the form will not be submitted until you fill all the gaps.”* (MOPC Nurse, IDI)
>
> *“It’s a check, but it’s also given another window where you can type a few things. But the nutritional assessment is a check. You will not be able to proceed.”* (Medical Superintendent, KII)

#### Individual motivation and professional ownership

Beyond digital controls, the data highlighted individual self-motivation, professional passion, and personal attitude as vital drivers of complete data documentation. Clinicians explained that when frontline staff maintain a positive attitude toward chronic care monitoring, they actively choose to go the extra mile, working through heavy patient volumes and time constraints to record patient details accurately:

> *“It has just to be someone who’s individually motivated to… Self-motivation. Yeah, to record that data.”* (Physician, IDI)
>
> *“Attitude is one. Because some people are just out of their attitude. We need to change our attitude. Because it’s not always time or it’s not always too much work. But some of us don’t have that passion. So, we really need to motivate our staff for them to have that positive attitude that will make them and will enable them to do the right things in completion. Because once you have that, you are motivated and you have that positive attitude. I’m sure this particular staff can go an extra mile despite the pressure of work and the rest. So, I think as an administration, it’s also our role to make sure that our staff are well-motivated to make them have a positive attitude. Then this will be a success. Yes.”* (MOPC Nurse, IDI)

#### Facility-level oversight committees and data review audits

The most successful structural enabler identified is the establishment of local facility-level oversight committees. Multiple institutions have formed dedicated Medicines and Therapeutics Committees (MTC) alongside Quality Improvement Teams (QIT) to actively manage care guidelines, monitor documentation standards, and run impact evaluations every quarter.

Additionally, some auxiliary departments have introduced internal monthly data reviews. These audits allow laboratory and clinical records staff to cross-check files, identify missing records, and update long-term clinical trends locally. These efforts insulate facility data loops from broader county-level communication failures:

> *“We also have data reviews; we introduced data reviews. Yeah, that are done, monthly so as we analyze this data, we are able to get those missing records and then we update ourselves, so they are really doing us good in ensuring completeness of data.”* (Laboratory Manager, IDI)
>
> *“Yes, there has been an effort, a deliberate effort to try and improve this. And as a facility for us, we recently formed two committees or teams. One is the MTC, which is Medicines and Therapeutics Committee. That’s chaired with one of our medical officers, and the secretary is the pharmacist. And the other committee is the Quality Improvement Team, which has a chair, a quality assurance officer, and a secretary who is the quality focal person. These two committees are supposed or they’re mandated to come up with these SOPs, ensure that they are followed, monitor the system, and do impact evaluations at the end of a period, maybe a quarter or a year, to see if we are improving.”* (Medical Superintendent, KII)

### Proposed systemic modifications and participant recommendations

When asked to propose specific modifications to the current data architecture, respondents across all administrative, clinical, and auxiliary departments provided a coherent blueprint for restructuring the digital health ecosystem. The overwhelming consensus focused on expanding the Taifa Care EMR platform from a generic administrative intake tool into an exhaustive, clinically specialized monitoring environment capable of capturing the full spectrum of microvascular and macrovascular diabetic pathologies.

#### EMR specialty checklist integration

A major proposed modification is the integration of an automated, interactive screening prompter directly into the EMR clinician interface. Frontline clinical officers and medical officers argued that the system should actively prompt users with diagnostic checklists based on the duration of the patient’s illness, acting as an electronic clinical decision support system:

> *“Number one, if we can have the screening tool incorporated in the system, so that it can make us and revive us and whoever is seeing the patient that this person needs to be done that, it will be of great help we also need those diagnostic and screening tools like the charts and if we can, we may have the fundoscopies and also of course we need at least to have refresher training so that at least we can be updated with the new way of managing those complications and screening them… so that we have a standard way of screening all those complications, and we have a prompt management of the complications any time they arise.”* (MOPC Clinical Officer, IDI)

To address the software’s current complexity, participants strongly recommended that government software engineers work closely with public facility managers to re-engineer or rebuild the system from scratch. They emphasized that the interface must balance clinical depth with operational simplicity, moving away from complex free-text input fields toward brief, structured checklists that accommodate high patient volumes:

> *“We get some software developers to tailor make it because this software should be tailor-made for facilities, for public facilities. But it is not. It is a complex software, and it is cumbersome to use. And also improve on the network maybe, that probably software developers to work on this software or develop a new one from scratch. It is possible… I would make sure that is as exhaustive as possible and include the capturing those complications… You will make that tool to be simple. For them, even if you ask a question, you’re using that tool, they’ll be able to answer you.”* (Medical Superintendent, KII)

#### Automated in-system data aggregation panels

Health records personnel and laboratory managers also noted that the EMR lacks built-in data aggregation and analysis features. They called for a dedicated reporting module within the EMR that can automatically analyze raw data and generate instant aggregate statistics, eliminating the need for manual tallying at month-end:

> *“For Taifa care, I think the incorporation of the whole workload register for diabetes should be incorporated in the system, the same way it is as a hard copy, to give us easy time when seeing these patients and when reporting… So, I think it is important for them to develop a situation where you have a phase in the system where you just press and get the analysis straight on. So, that is lacking.”* (HRIO, IDI)

Auxiliary departments recommended a decentralized, department-specific digital registry system. Under this framework, pharmacy, laboratory, and records teams would each have specialized entry screens tailored to their specific roles, ensuring that chronic disease tracking is maintained across all points of care:

> *“I would recommend establishing a dedicated diabetes register, similar to how other diseases have their own. Every department—pharmacy, lab, and HR—would have their own specific section to fill out. I think a register that captures relevant information and is department-specific would be best.”* (Pharmacy Manager, IDI)

#### Patient-facing consumer applications

Finally, administrative heads proposed extending the system’s data architecture into a patient-facing consumer platform. They recommended developing secure, mobile phone applications that sync with the facility’s EMR. This would allow patients to access their laboratory metrics and monitor their long-term clinical progress, shifting the care paradigm toward a bidirectional model:

> *“I think one more fact I think that should be added is that I think this data should also be not only made for the doctor, the clinician, the patient should also have their own data accessible to them. So, this brings into light things such as maybe apps for the patient so that maybe if the doctor captures the blood, because for this patient today, the patient should also see this from their own app where they can see their progress over time. So, I think when it comes to data, it should be both ways.”* (Medical Superintendent, KII)

### Structural concordance and empirical cadre triangulation

A final cross-cutting review of the qualitative data highlights clear areas of agreement and key points of difference across institutional layers, professional cadres, and hospital systems. These patterns show how organizational role and facility setup directly influence a provider’s view of data quality and resource needs.

#### Key points of convergence

The qualitative analysis revealed strong agreement across all 35 study participants and professional cadres regarding several core operational issues:

- **EMR Network Instability:** Respondents from every department reported that chronic software downtime and network instability within the Taifa Care platform act as the main barriers to reliable digital health data management.
- **Severe Human Resource Deficits:** Participants universally agreed that heavy patient workloads (30–35 cases per day per clinician) combined with severe understaffing drive data omissions, rushed consultations, and poor recording habits.
- **Duplicate Hybrid Recording Workflows:** Every evaluated facility runs duplicate parallel workflows. Staff simultaneously navigate electronic registers and paper charts to protect against sudden software failures and power grid drops.
- **Segmented Infectious Disease Silos:** Respondents confirmed that comorbid HIV and TB management operates on completely independent clinical tracks, whereas metabolic nutrition counseling is successfully integrated into routine diabetes outpatient care.
- **Training and Job Aid Depletion:** Across all cadres, participants agreed that they are left out of continuous medical education (CME) and lack localized diagnostic job aids. Frontline teams must rely almost entirely on their pre-service college memories.

#### Key points of analytical divergence

The thematic framework highlighted clear areas of disagreement between specific professional cadres and facility types:

- **Conflict Regarding Complication Tools:** A sharp disconnect exists between records management and clinical staff. HRIOs insisted that standard MOH registries are adequate for tracking advanced pathologies if filled correctly. In contrast, frontline clinical officers, nurses, and physicians argued that these general tools lack the dedicated fields or secondary sub-codes required to log specific microvascular and macrovascular complications.
- **Infrastructural Divide in Power Stability:** While the majority of sub-county clinical operators identified regular power outages as a primary driver of system downtime and documentation failure, administrative leadership at specific institutions noted that recent investments in localized solar energy grids have insulated their departments from these power grid drops.

The table below links the complete set of core empirical themes identified across the Kisumu County public health network to their specific operational challenges and systemic consequences.

**Table 2.** Summary Matrix of Empirical Themes, Typologies, and Illustrative Evidence.

| **Core Empirical Theme** | **Specific Documentation/SOP Tools** | **Systemic Operational Barriers** | **Consequences for Data Integrity & Patient Care** |
|---|---|---|---|
| **Diabetes Documentation Tools** | • Taifa Care EMR System<br>• Paper Registers & Patient Files<br>• MOH 240, 706, 643 (Lab) | • Frequent power outages<br>• Unstable network connectivity<br>• Lack of back-entry protocols | • Duplicate manual and digital workflows<br>• Loss of monthly data and reports<br>• Incomplete longitudinal patient records |
| **Sociodemographic & Risk Factors** | • Initial EMR registration intake<br>• Hardcopy intake charts<br>• Separate Wellness Clinic logs | • High patient-to-staff ratios<br>• Optional EMR fields encourage data skipping<br>• Fragmented communication with nutritionists | • Incomplete baseline files (missing addresses/dates)<br>• Omission of lifestyle and genetic risk factors<br>• Nutritional counseling outcomes are unrecorded |
| **Physical Examination & SOPs** | • MOH National NCD Guidebook<br>• Acute DKA protocols<br>• Basic Triage Logbooks | • Extreme point-of-care tool deficits<br>• Lack of printed, facility-level templates<br>• Reliance on pre-service college memory | • Screening is entirely reactive, driven by symptoms<br>• Retinopathy missed due to missing fundus cameras<br>• Neuropathy missed due to lack of monofilaments |
| **Microvascular Complication Data** | • General progress note fields<br>• MOH 705A/B & MOH 717 Logs<br>• EMR generic entry fields | • Absence of complication data forms<br>• "DDM" abbreviation practices<br>• Conflicting tool knowledge across cadres | • Advanced cases hidden within general notes<br>• Complications completely omitted from digital records<br>• Forced, resource-driven outward tertiary referrals |
| **Patient Treatment & Integration** | • Separate CCC Database Logs<br>• Paper OPD Triage Registers<br>• Standard Physical Referral Notes | • Isolated parallel clinic operations<br>• Absence of a Health Information Exchange<br>• Reliance on patient-led paper loops | • Comorbid HIV/TB risks skipped during clinics<br>• Total loss of clinical tracking after referral<br>• Successful capture of baseline nutrition metrics |
| **Laboratory Data Pipelines** | • Taifa Care Request Dashboard<br>• Lab Workload Registers<br>• Form MOH 240 Logs | • Lack of patient history indicators on screen<br>• Incomplete data entry after network drops<br>• System-wide data synchronization delays | • Results drop out of clinician views during outages<br>• Lab staff operate without chronic illness context<br>• Vital long-term diagnostic tracking is broken |
| **Pharmacy Dispensing Systems** | • Digital Prescribing Interface<br>• Traditional Manual Bin Cards<br>• Hardcopy Out-of-Pocket Scripts | • Prescription-only data configurations<br>• Supply deficits for chronic disease drugs<br>• Lack of in-system messaging features | • Pharmacists must manually pull patient histories<br>• Inter-departmental coordination relies on phone calls<br>• Stock level tracking suffers during downtime |
| **Data Systems & KHIS Reporting** | • KHIS Electronic Upload Forms<br>• Form MOH 740 NCD Ledger Sheets<br>• Manual Tally Spreadsheets | • Lack of complication reporting metrics<br>• Dropdown EMR failures forcing manual pivots<br>• Absence of specialized sub-county physicians | • Advanced clinical findings hidden from master data<br>• Reconciling reports causes confusion at month-end<br>• County databases focus entirely on general case counts |
| **EMR Design & Platform Gaps** | • Taifa Care Digital Templates<br>• Historical MOH Paper Blueprints<br>• Legacy Architecture Code | • Software built on outdated paper register designs<br>• Chronic platform instability and data dropping<br>• Complete lack of system synchronization with KHIS | • Total absence of dedicated diabetes registry modules<br>• Loss of entered records limits diagnostic reviews<br>• Records personnel forced into manual data uploads |
| **Feedback & Staffing Barriers** | • Administrative Tally Sheets<br>• Local MOPC Workload Logs<br>• Regional Staffing Mandates | • Communication loops restricted to records clerks<br>• Extreme understaffing (80% MO / 70% CO gaps)<br>• Chronic shortage of in-service refresher training | • Identical recording mistakes repeat indefinitely<br>• High workloads (30-35 cases/day) drop clinical tracking<br>• Staff survive entirely on pre-service college memories |
| **Staff Churn & Supply Depletion** | • Rotational Intern Rosters<br>• Un-oriented Register Logs<br>• Quarterly Facility Budgets | • Continuous clinician rotations without clinic orientation<br>• Deploying tools without accompanying provider training<br>• Paper and toner shortages at the end of budget quarters | • Unstandardized, person-to-person recording variations<br>• Knowledge gaps regarding required NCD indicators<br>• Fragmented manual records and missing charts |
| **Local Clinical Enablers** | • Mandatory EMR Checkboxes<br>• Local QIT / MTC Charters<br>• Lab Data Review Sheets | • None (Acts as a system optimizer)<br>• Requires strong personal self-motivation and passion<br>• High workload pressure limits committee reach | • Software barriers prevent clinicians from skipping metrics<br>• Audits find missing records and update charts locally<br>• Motivated clinicians go extra mile to complete charts |
| **Systemic Modifications** | • Automated EMR Prompt Panels<br>• Departmental Registry Portals<br>• Patient-Facing Mobile Apps | • Complex and unrefined software blueprints<br>• Lack of integrated data analysis features<br>• Digital barriers that exclude the patient from data | • Standardized prompting for multi-organ screenings<br>• Instant aggregate statistics at facility level<br>• Bidirectional progress monitoring apps for patients |

## Discussion

The operational and structural findings of this study expose a critical health systems delivery gap in low- and middle-income countries: the strict organizational and digital fragmentation of care delivery within public healthcare facilities. Analyzing the data through a health systems policy lens reveals that the public health architecture across Kisumu County hospitals remains deeply rooted in historical, disease-specific funding pipelines. For decades, international global health assistance in sub-Saharan Africa has prioritized infectious diseases like Human Immunodeficiency Virus (HIV) and Tuberculosis through well-funded, vertical care models [16].

Our data shows that this vertical approach has left behind a legacy of deeply siloed operations, where HIV Comprehensive Care Centres (CCC) and TB clinics run entirely parallel to emerging chronic non-communicable disease (NCD) services. This absolute segregation of data systems, clinical staff, and file registries means that cross-departmental coordination rarely takes place[17], mirroring quantitative evidence from Kenya showing that fewer than one in seven diabetic patients receive an annual retinal examination largely due to absent provider referrals [18]. A particularly concerning consequence of this structural isolation is the entry-point screening failure documented among diabetes review patients [17]. Because these chronic care patients bypass general Outpatient Department triage lanes to access their specialized reviews, they systematically miss primary respiratory surveillance [18]. This operational loop effectively locks out a high-risk metabolic cohort from vital infectious disease safety nets, illustrating how unintegrated health services actively undermine national universal health screening mandates.

At the frontline level, this lack of organizational integration is severely worsened by an acute human resource crisis [19]. The clinical reality of handling 30 to 35 complex chronic patients per day exposes clinicians to severe cognitive fatigue, creating a sharp decline in documentation quality as the shift progresses [20]. This operational reality refutes high-level policy expectations that assume clinicians can easily execute complex, time-consuming history-taking or deep microvascular assessments during rapid-fire public clinics. This vulnerability is made even worse by severe structural understaffing, highlighted by an estimated 80% vacancy rate for Medical Officers, a 60% to 70% deficit in Clinical Officers, and a total absence of supervising specialist physicians at participating county hospitals [21].

To survive these staffing gaps, public hospitals rely on a highly unstable workforce of rotating medical interns and attachés [21]. Because these temporary personnel rotate out of the department every few months, the facility’s data collection habits are systematically wiped out. New interns are routinely thrown into busy clinics with zero pre-training or formal orientation regarding local data registries, forcing them to survive entirely on basic college memory. This high workforce velocity breaks the continuity of longitudinal data tracking and shows that top-down digital tool rollouts are unsustainable unless the underlying health system includes standardized onboarding structures [10, 12].

Furthermore, the study reveals that the health system’s ability to maintain stable data pipelines is heavily dependent on local budget cycles and supply chain reliability [22]. The dual-documentation hybrid setup—where facilities must maintain manual paper backups due to frequent Taifa Care Electronic Medical Record (EMR) crashes—collapses predictably toward the end of fiscal budget quarters. Total stockouts of basic consumables like paper, charts, and copier toners leave facilities unable to track longitudinal data or print essential lab panels during network blackouts. This administrative breakdown matches supply chain fractures in the pharmacy, where stockouts of core NCD drugs force overextended technicians to hand out written prescriptions for out-of-pocket external purchase [22]. Because the national Social Health Authority (SHA) mechanism offers no financial buffer for external procurement, economically vulnerable patients face severe treatment gaps [23]. This financial barrier leads directly to accelerated microvascular organ damage, demonstrating how local supply chain failures directly cause advanced clinical complications.

On a macro-logistical scale, this fragmentation extends into a complete cross-facility referral feedback failure. Because the county health network lacks a shared Health Information Exchange (HIE), different county hospitals operate on entirely isolated software systems that cannot communicate digitally across facility boundaries [10, 11]. This technological barrier forces the tracking of complex surgical interventions to rely entirely on a back-referral return note carried back by the patient. If a patient loses this slip of paper, or if a digital referral center refuses to print a manual note, the referring facility receives zero feedback. Clinicians are left completely blind to major health developments, including amputations or medication adjustments made at referral centers, disrupting the continuous case management required for chronic care [24].

Despite these massive operational challenges, the study identified powerful localized enablers that offer a clear path forward for successful system changes. The proactive launch of facility-level Quality Improvement Teams (QITs) and Medicines and Therapeutics Committees (MTCs) proves that local clinical leaders can step in to drive accountability. By running monthly data reviews and local peer continuous medical education (CME) forums, these committees successfully trace missing records and correct data gaps retrospectively.

Additionally, the presence of hard-coded sequential validation logic within the current EMR-which blocks workflow progression until specific data entries, like nutrition fields, are completed-shows that automated system hard-stops successfully eliminate human forgetfulness under intense workloads. To ensure a tools-based framework like the proposed Diabetes Complication Assessment Tool (D-CAT) can scale successfully, it must leverage these local enablers. The D-CAT must move away from complex, text-heavy data fields and deploy an exhaustive-yet-simple, wizard-guided interface built on 60-second binary checkboxes, run directly through active facility QITs, and backed by automated referral voucher generation to bypass systemic bottlenecks and protect data continuity across the region.

### Study limitations

While this study provides essential cross-functional insights into the public chronic care infrastructure, several limitations must be acknowledged. First, because this evaluation was strictly qualitative and conducted within six public county hospitals in a single county in Western Kenya, the findings regarding technical system crashes and consumable stockouts may not reflect the operational status of private, faith-based, or higher-tier national teaching hospitals across East Africa. Second, this study focused entirely on the lived experiences, technical knowledge, and electronic logging workflows of institutional leaders and frontline healthcare practitioners; it did not capture the direct healthcare-seeking perspectives, compliance motivations, or financial navigation strategies of the diabetic patients themselves. Lastly, due to the rapid structural transition from the legacy National Hospital Insurance Fund (NHIF) to the new Social Health Authority (SHA) framework during the data collection window, some participant responses regarding billing procedures and reimbursement processing delays reflected early transitional bottlenecks rather than a stable, fully optimized national health insurance model.

## Conclusion

Kisumu County hospitals suffer from fragmented, disease-specific care silos that isolate chronic non-communicable disease (NCD) care from well-funded infectious disease networks, causing critical screening failures. Frontline data collection is undermined by severe Medical Officer shortages (80% vacancy rate), high clinician rotation, and frequent administrative supply stockouts. Furthermore, the lack of a shared Health Information Exchange (HIE) hides vital referral outcomes from clinicians. To transform this fragile system, health policymakers and digital health developers must leverage proactive, facility-led Quality Improvement Teams (QITs). Deploying a wizard-guided Diabetes Complication Assessment Tool (D-CAT) with fast, binary checkboxes will secure essential regional data continuity.

## Data Availability

Data cannot be shared publicly because the qualitative interview transcripts contain detailed institutional workflows, digital system accounts, and -level operational descriptions from six named public county hospitals in Kisumu County, which could compromise participant confidentiality and institutional anonymity. De-identified data excerpts are available from the Masinde Muliro University of Science and Technology Institutional Scientific and Ethics Review Committee (contact via Reference: MMUST/ISERC/194/2025) for researchers who meet the criteria for access to confidential data. During the preparation of this manuscript, the authors used a large language model (Google Gemini) solely to assist with language editing, structural formatting, and reference style verification. All qualitative data collection, transcription, NVivo coding, framework analysis, and scientific interpretations were conducted independently by the authors. After using this tool, the authors reviewed and edited the text as needed and take full responsibility for the accuracy, integrity, and originality of the published article.

## Acknowledgments

The authors thank the Kisumu County Department of Health, the hospital leadership and frontline healthcare workers across the six participating county hospitals, and the qualitative research assistants for their support during data collection.

